# Psychotic-Like Experiences and Social Functioning: The Impact of Adversity and Distress

**DOI:** 10.64898/2026.12.12.26370301

**Authors:** Grace Kiernan, Maximilian Niggemeier, Phuong-Mi Nguyen, Lucia Valmaggia, Mar Rus-Calafell

## Abstract

**Background:** Psychotic-like experiences (PLEs) form a transdiagnostic, extended phenotype along the psychosis continuum and are often associated with impairments in social functioning. To clarify mechanisms linking PLEs and social functioning, we examined whether social anxiety, fear of negative evaluation (FNE) and perceived social rank predict PLE-related distress, and whether adversity and PLE-related distress mediate the associations between PLEs and these social-cognitive and affective aspects of social functioning.

**Methods:** This secondary analysis of a virtual reality study included 139 adolescents. Participants were allocated to the highly indicative PLE group (HIP group, *n*=84) or to a group reporting less indicative or no PLEs (no-HIP, *n*=55). In the HIP group, multiple linear regressions tested whether social anxiety, FNE, and perceived social rank predicted HIP-related distress. Parallel mediation analyses tested whether adversity and PLE-related distress mediated the associations between HIP and each aspect of social functioning.

**Results:** Across all mediation models, a higher number of HIP was associated with greater adversity exposure and greater HIP-related distress. Perceived social rank was the only significant predictor of HIP-related distress. HIP had a significant indirect effect on perceived social rank through HIP-related distress, but not through adversity. No indirect effects were found for social anxiety or FNE.

**Conclusion:** HIP-related distress may help explain why adolescents who experience more HIP appraise their social rank as lower. The results support the key premises of the cognitive model of psychosis, which emphasise the role of appraisals, and underline the role of perceived social rank as a potential target for early detection and intervention.

## Introduction

Psychotic-like Experiences (PLEs) are an umbrella term for experiences such as subclinical auditory and visual hallucinations, other perceptual anomalies, or beliefs of harm from others [1]. They are particularly prevalent in adolescence [2] and mostly transient [3]. Nonetheless, these experiences are found to be significant risk factors for transitioning to psychosis [4] and other mental disorders [2], supporting the conceptualisation of PLEs as part of a broader developmental and transdiagnostic phenotype rather than simply an attenuated form of psychosis [5]. These findings make PLEs important targets for prevention research and raise the question of how to distinguish between benign and clinically relevant PLEs.

The clinical relevance of PLEs may depend partly on how they affect social functioning. In individuals at clinical high risk (CHR) [6], declining social functioning is one of the main predictors of transition to psychosis [7]. Several affective and social-cognitive factors are closely linked to social functioning. Social anxiety reflects affective and behavioural difficulties in social situations. [8]. Fear of negative evaluation (FNE) reflects concern about being judged by others [9], and perceived social rank reflects how people appraise their social standing relative to others [10].

While the association between CHR status and impaired social functioning is well established, less is known about how and when social difficulties emerge in adolescents with PLEs, what risk they carry, and which mechanisms underlie them. The association between PLEs and social functioning may depend on factors beyond the mere occurrence of PLEs. In a comparison of four groups of youth, namely persistent distressing, transient distressing, persistent non-distressing, and transient non-distressing PLEs, youth with persistent, distressing PLEs showed the greatest impairments in functioning and had also experienced more adversity [3]. PLE-related distress and experiences of adversity may therefore characterise more impairing PLE presentations and indicate higher clinical relevance, representing two potential mechanisms warranting closer investigation.

PLE-related distress has been found to be predicted by greater PLE frequency, intensity, and persistence, as well as environmental factors such as trauma [11]. PLE-related distress also appears to depend on the type of PLE being experienced [12]. In individuals at CHR, PLE-related distress is higher compared to individuals with other psychiatric disorders [13], heightens risk of transition to psychosis [14], and negatively affects clinical trajectory across diagnoses [15]. Although distress may be more meaningful for clinical risk assessment than PLE persistence [13-15], the implications of distress in subclinical PLEs for risk and prognosis remain less clear and warrant further research.

Early adversity is found to be highly associated with psychosis risk in a dose-response relationship, significantly impacting symptom severity, and is predictive of transition to psychosis [16, 17]. In individuals experiencing PLEs, the prevalence of early adversity is around 60% [18]. Early adversity is also associated with social dysfunction in individuals both with and without PLEs [19, 20]. In a large adult sample, social functioning was found to mediate the relationship between early adversity and experiencing both PLEs and psychosis [19].

While assessing distress and adversity in individuals with PLEs appears well-justified, more research is needed to understand their role in individuals experiencing PLEs and social difficulties. Clarifying the relationships between these factors may improve identification of at-risk individuals and support the development of effective interventions. The present study is a secondary analysis building on a previous virtual reality (VR) study [21] which explored components of social performance in two subgroups of adolescents. The first group reported highly indicative positive PLEs (HIP), which included subclinical hallucinations and delusions. The second group reported no or less indicative PLEs (no-HIP). Adolescents with HIP rated their own social performance as worse than the no-HIP group did, which suggests that adolescents with HIP may present specific difficulties related to social performance.

To further inform the above-mentioned findings and improve understanding of the relationship between different PLE subtypes and social functioning, the present study explored two potential mediators: adversity and PLE-related distress. We hypothesised (1) social anxiety, FNE and perceived social rank would predict HIP-related distress, and (2) adversity and HIP-related distress would mediate the associations between HIP and each of these three social factors.

## Methods

### 2.1 Study Design and Participants

The original cross-sectional, experimental, between-group comparison study used purposive sampling [21]. Participants were recruited from a longitudinal cohort study (YVORI_Pro) [22] between March and June 2023. The study recruited participants from schools in North Rhine-Westphalia and included 4 assessment points: baseline, 6-month follow-up, 12-month follow-up, and 24-month follow-up. Participants included in the VR study were recruited from those who completed the 12-month follow-up (*N* = 1064). Six schools agreed to support recruitment for the VR experimental study: three enabled recruitment and data collection at the schools, while three permitted recruitment for participation at the Ruhr-Universität Bochum. Participants were invited based on pre-defined stratification criteria following self-reported PLEs at the 12-month follow-up assessment of YVORI_Pro. Participants were eligible if they met the following criteria: (1) aged 13-19, (2) capacity to give informed consent, and (3) sufficient language skills in German. An independent research worker, not involved in data collection, screened potential participants for eligibility. Participants provided written informed consent. For participants under 16 years of age, consent was also obtained from a parent or guardian. A random sample of 658 participants was invited to take part in the study. The original [21] was developed with feedback from a lived experience advisory group. Ethical approval for the original study, including the secondary analyses reported here, was granted by the Ethics Committee of the Faculty of Psychology, Ruhr University Bochum (632R1), and pre-registered on OSF [23]

### 2.2 Measures

#### Psychotic Experiences Inventory (PEI)

The Psychotic Experiences Inventory (PEI) [24] is an 11-item self-report questionnaire designed to assess psychotic experiences in the general population and clinical settings from age 12 years to adulthood. With permission from the authors, the questionnaire was translated into German and back-translated for the YVORI_Pro study by an external editor. The original authors approved the translated version of the questionnaire. This study uses the same categorisation as Kiernan et al. [21], allocating participants indicating at least one HIP in the last 12 months to the “HIP” group if the participant scored *“true”* for at least one of the following three items: 3 “*I often feel suspicious of other people, like they can’t be trusted*”, 7 “*I hear voices or sounds that other people can’t hear*”, and 9 “*I sometimes see people or faces, even though no one’s really there*”. All other participants were allocated to the “no-HIP” group. HIP-related distress was calculated by summing the PEI distress ratings across the three HIP items and dividing the resulting score by three. Higher scores indicated greater overall distress related to HIP. The total score demonstrated excellent internal consistency (Cronbach’s α =.91) and very good convergent validity with the Community Assessment of Psychic Experiences 15 (*r* =.69, *p* < 0.001).

#### Trauma and Life Events (TALE) Checklist

The Trauma and Life Events (TALE) Checklist [25] is a screening instrument specifically designed to screen trauma in psychosis services. It is a 21-item self-report checklist assessing traumatic and adverse life experiences. Each event (e.g., “Bullying or harassment at school, work or on the street (e.g. people saying hurtful things, hitting or shoving)” is scored for its occurrence, whether it happened repeatedly, and at what age it occurred. The number of reported events is summed up to calculate a score reflecting experiences of adversity. The TALE has demonstrated content and construct validity as well as acceptable short-term test–retest reliability in its original validation study [25].

#### Liebowitz Social Anxiety Scale for Children and Adolescents (LSAS-CA-SR)

The Liebowitz Social Anxiety Scale for Children and Adolescents (LSAS-CA-SR) [8] is a 24-item self-report questionnaire designed to assess anxiety and avoidance in 24 social situations, 12 situations in which one must socially interact with others (e.g., “*Going to a party*.” or “*Giving a report to a group*.”). For each of those situations, one must evaluate fear or anxiety (“0 = None” to “3 = Severe”), as well as how often these situations are avoided (“0 = Never (0%)” to 3 = Usually” (67-100%). The LSAS-CA-SR has shown high internal consistency (Cronbach’s α = .90-.97) and test-retest reliability (intraclass correlation coefficient = 0.89-0.94), as well as good validity [8].

#### Brief Fear of Negative Evaluation (BFNE) Scale

The German version of the Brief Fear of Negative Evaluation (BFNE) Scale [9] is a 12-item, five-point Likert scale self-report questionnaire used to measure FNE by others in youth populations. Item scores are summed up to build a total score for FNE. The BFNE has shown good internal consistency and validity as an assessment tool [26, 9].

#### Social Comparison Scale (SCS)

The Social Comparison Scale (SCS) [10] is an 11-item, 10-point Likert-scale self-report questionnaire used to assess the perceived social rank compared to others. An independent editor translated the SCS into German and back into English, and the authors modified it for the VR scenario [21]. Participants completed the sentence *“Compared to the people in the virtual reality scenario I feel…”*, followed by the dimension (e.g., *“1 = Inferior”* to *“10 = Superior”*). Item scores are summed up to build a total score for perceived social rank. The higher the score, the higher the perceived social rank in comparison to the avatars in the VR scenario. The SCS has shown good internal consistency (Cronbach α = .88) and validity [10].

### 2.3 Procedure

Participants and, if under 16 years of age, their parents provided written informed consent. The PEI and the TALE were assessed in the 12-month follow-up of the original larger cohort study [22]. Baseline questionnaires, including demographics, the LSAS-CA-SR, and the BFNE Scale, were assessed before participants entered the virtual reality (VR) scenario. They then completed a brief VR tutorial before entering the virtual environment and moving through three levels of social ambiguity in a virtual social schoolyard scenario (see Fig. 1 for examples). Social ambiguity varied based on the manipulation of two variables: crowd density and verbal comments made by the avatars. After each level, participants reported state level of anxiety, FNE, social avoidance and self-confidence using a virtual interface. All participants entered L1 before entering L2 or L3. Participants then exited the VR paradigm and completed VR-specific measures, including the SCS. For more information on the original VR study, including a detailed description of the VR paradigm, see Kiernan et al. [21].

**Figure 1.**
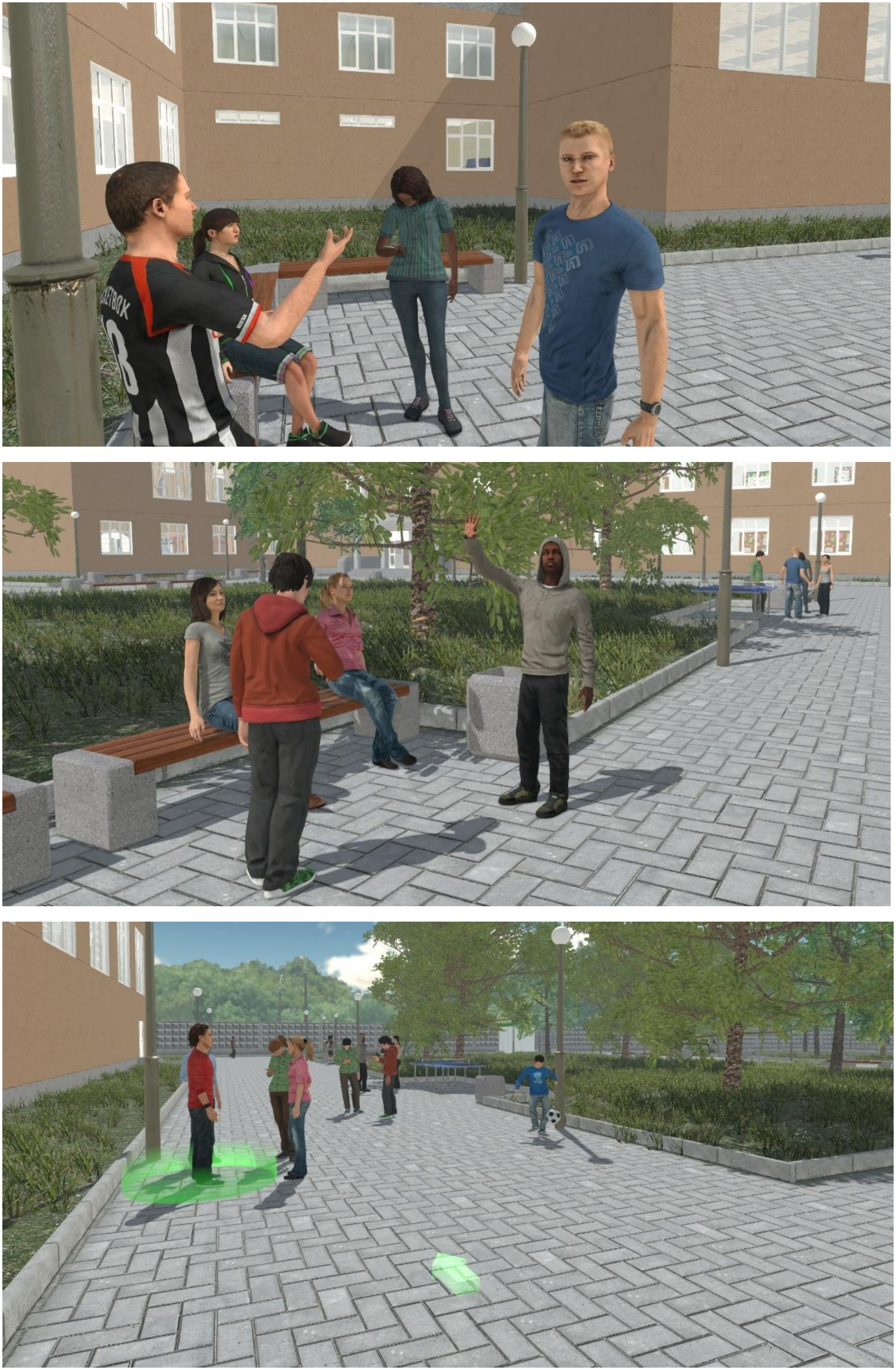
Examples of the virtual schoolyard scenario

### 2.4 Statistical Procedures

All analyses were conducted in RStudio version 2023.6.0.421 [27], with statistical significance set at *p* < .05. Outliers were retained and missing data were not imputed. Pearson’s product-moment correlations were calculated for HIP (Supplementary materials, Table S1). Regression assumptions were assessed using the Breusch–Pagan test for heteroscedasticity and variance inflation factors for multicollinearity.

To test whether social anxiety, FNE and perceived social rank predicted HIP-related distress, we ran a multiple linear regression. Mean HIP-related distress was the outcome and social anxiety (LSAS-CA), fear of negative evaluation (BFNE), and perceived social rank (SCS) were entered simultaneously as predictors.

To test whether adversity and HIP-related distress mediated the relationship between HIP and the three subjective social-cognitive and affective aspects of social functioning, we estimated parallel mediation models among adolescents with HIP. The number of endorsed HIP was the independent variable. Adversity (TALE total score) and mean HIP-related distress were parallel mediators. Outcomes were social anxiety (Model 1), FNE (Model 2), and perceived social rank (Model 3). All variables were entered untransformed. Indirect effects were estimated using nonparametric bootstrapping with 5,000 samples and bias-corrected 95% confidence intervals. Because the data are cross-sectional, all mediation terminology refers to statistical indirect associations and does not imply temporal ordering or causality.

## Results

The final sample consisted of *N*=139 participants (37% female, 63% male, 0% non-binary) (Table 1). Participants were allocated to one of two groups based on the previous group classification by Kiernan et al. [21], *N*=84 (60%) reported at least one HIP and were included in the HIP group for the primary analyses. The remaining *N*=55 (40%) reported either no-HIP or no PLE and were allocated to the no-HIP group.

**Table 1.** Demographic and clinical characteristics by PLE group.

|  | HIP group<br>(n = 84) | No-HIP group<br>(n = 55) |
|---|---|---|
| Gender |  |  |
| Female | 26 (31.0%) | 25 (45.5%) |
| Male | 58 (69.0%) | 30 (54.5%) |
| Native language |  |  |
| German | 62 (73.8%) | 46 (83.6%) |
| Other/bilingual | 22 (26.2%) | 9 (16.4%) |
| Citizenship |  |  |
| German citizenship | 74 (88.1%) | 51 (92.7%) |
| Other citizenship | 10 (11.9%) | 4 (7.3%) |
| Age | 15.7 (1.01) | 15.6 (1.11) |
| Number of HIP | 1.66 (0.81) | — |
| Paranoid ideation | 76 (90.5%) | — |
| Auditory hallucinations | 28 (33.3%) | — |
| Visual hallucinations | 35 (41.7%) | — |
| HIP-related distress | 0.77 (0.70) | — |
| No-HIP-related distress | 0.80 (0.79) | 0.25 (0.41) |
| TALE endorsement of adverse events | 4.13 (3.44) | 2.00 (2.24) |

*Note.* HIP = highly indicative psychotic-like experience. TALE= Trauma and life events checklist. Data are mean (SD) or n (%), unless otherwise specified.

### 3.1 Social-cognitive and affective aspects of social functioning as predictors of HIP-related distress

The mean HIP-related distress score was M= .774 (SD = .704) (Table S1). Evidence of homoscedasticity was observed (Breusch–Pagan test *p*=.808). Variance inflation factors for the LSAS-CA score (*VIF*=2.07), the total BFNE score (*VIF*=2.18), and the total SCS score (*VIF*=1.26) were all acceptable; therefore, multicollinearity was not a concern [28]. In the multiple regression, perceived social rank was the only aspect of social functioning significantly predicting HIP-related distress (Table 2). Thus, higher perceived social rank was associated with lower HIP-related distress (*p*= .002) and uniquely accounted for 11.4% of its variance; social anxiety and FNE did not significantly predict HIP-related distress.

**Table 2.** Multiple regression of predictors of HIP-related distress in the HIP group.

| Predictor | b | SE | 95% CI | *p* | *sr2* |
|---|---|---|---|---|---|
| Intercept | 1.530 | .370 | [.790, 2.270] | < .001 | — |
| Social anxiety (LSAS-CA) | .003 | .004 | [-.004, .010] | .337 | — |
| Fear of negative evaluation (FNE) | -.006 | .007 | [-.020, .010] | .431 | — |
| Perceived social rank (SCS) | -.020 | .010 | [-.030, -.010] | .002 | .114 |

*Note.* N = 84. Unstandardised coefficients are reported. LSAS-CA = Liebowitz Social Anxiety Scale for Children and Adolescents; FNE = Brief Fear of Negative Evaluation Scale; SCS = Social Comparison Scale; sr<sup>2</sup> = squared semipartial correlation (only reported for the significant SCS predictor).

### 3.2 Adversity and HIP-related distress as mediators between HIP and social-cognitive and affective aspects of social functioning

Across all three mediation models (Fig.2), a higher number of HIP was associated with greater adversity exposure and greater HIP-related distress (both *p* ≤ .005). Neither adversity nor HIP-related distress showed significant indirect effects on social anxiety or FNE (all *p* ≥ .238). For perceived social rank, the indirect effect through HIP-related distress was significant (*b* = −4.45, *SE* = 1.99, 95% CI [−9.05, −0.96], *p* = .025) A higher number of HIP was associated with more distress, which in turn was associated with lower perceived social rank. Neither the indirect effect through adversity (*p* = .987) nor the remaining direct effect (*p* = .617) were significant. Complete mediation statistics are presented in Supplementary Table S2.

**Figure 2.**
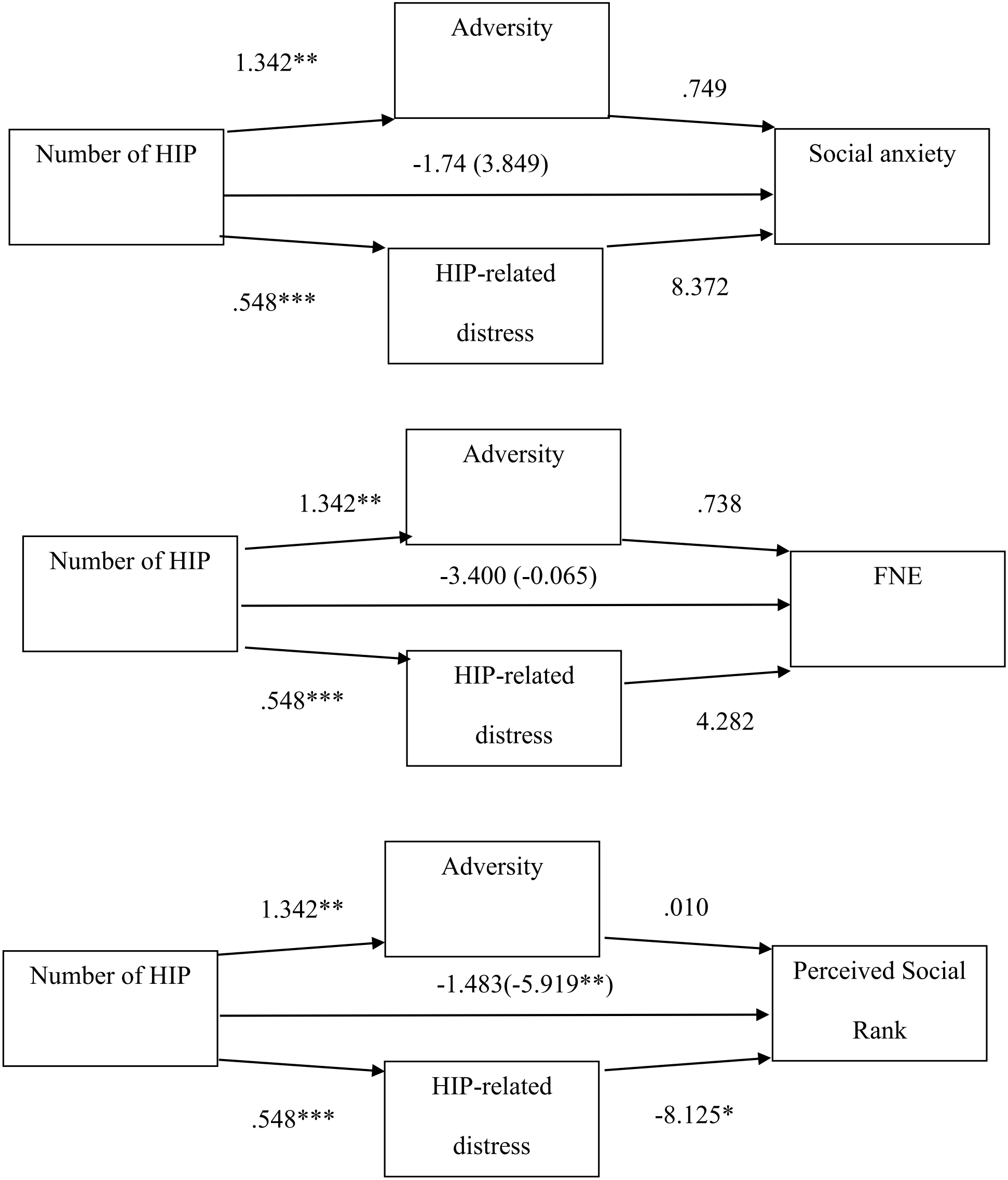
Parallel mediation models examining adversity and HIP-related distress as potential mediators of the associations between the number of endorsed HIP and social anxiety, fear of negative evaluation, and perceived social rank. *Note*: * = p < .05, ** = p < .01, *** = p < .001. HIP = highly indicative psychotic-like experiences; FNE= fear of negative evaluation. See Table S2 for complete mediation statistics.

## Discussion

This study examined whether adversity and PLE-related distress mediate the associations between HIP and three social outcomes in adolescents: social anxiety, FNE, and perceived social rank. Both hypotheses were partially supported. Of the three social factors, only perceived social rank was independently associated with HIP-related distress.

Adolescents who endorsed more HIP items reported greater adversity and greater HIP-related distress. However, only distress was in turn associated with lower perceived social rank. The number of HIP therefore showed a significant indirect association with perceived social rank through HIP-related distress, but no indirect association with social anxiety or FNE, and adversity did not mediate any of the associations.

While previous analysis of the same sample showed that HIP were associated with higher social anxiety and FNE and lower perceived social rank [21], the present study suggests that these social-cognitive and affective aspects of social functioning may relate differently to PLE and to PLE-related distress. This is consistent with previous research showing that psychotic experiences and the distress they cause have distinct associations with different social factors [29]. Perceived social rank appears to be particularly relevant, consistent with studies linking low perceived social rank specifically to paranoid ideation [30]. Because the HIP classification does not distinguish between unusual sensory experiences and paranoid ideation, future research should examine these two types of PLE separately. This would clarify the role of PLE-related distress in the relationship between HIP and social functioning.

One possible explanation for why only perceived social rank was associated with HIP-related distress may lie in how the measures were administered. Social anxiety and FNE capture relatively general, trait-like emotional and cognitive tendencies. Perceived social rank, by contrast, was assessed immediately after a virtual social interaction and in relation to others within the virtual environment, and therefore reflects a more situation-specific social appraisal. This distinction may be particularly relevant to cognitive models, which emphasise the role of appraisals of anomalous experiences and social situations in generating distress and impairment [31].

In the present study, a higher number of endorsed HIP were associated with greater distress, which in turn was associated with lower perceived social rank. This is consistent with research suggesting that the meaning and distress attributed to anomalous experiences may be particularly relevant to their functional impact [13, 15]. It also fits previous findings linking low perceived social rank to PLEs [32] and to paranoid appraisal in individuals at CHR [33]. However, the cross-sectional design means the direction of this relationship cannot be determined from the present data. Low perceived social rank may heighten PLE-related distress, distress may lower rank appraisals, or the two may reinforce each other. Longitudinal research is needed to distinguish these possibilities. Nonetheless, social rank appraisals may be a useful target for early intervention.

While a higher endorsed number of HIP was associated with higher rates of adversity, consistent with previous research linking adverse experiences to PLEs [19] and particularly to distressing PLEs [3], adversity did not significantly account for the association between HIP and any of the three social-cognitive and affective aspects of social functioning. Adversity may be more strongly related to other aspects of social functioning than those we measured, such as social participation or interpersonal trust. Moreover, adversity may influence social functioning through more complex pathways involving, e.g., altered social cognition [34] or heightened stress sensitivity [35, 36]. Thus, the absence of an indirect effect appears to concern the specific pathways tested rather than the broader association between adversity and PLEs.

Rather than PLEs forming a single, uniform category, HIP and no-HIP may relate differently to distress and social functioning. This supports the view that they represent different markers of psychopathology along the psychosis continuum [37, 38]. The present findings also add nuance to earlier analyses. In the wider cohort, positive PLEs were strongly associated with anxiety [22]. In this sample, adolescents with HIP reported higher social anxiety and FNE than those without HIP [21]. Together, these studies describe differences between the groups, while the present study adds how PLE-related distress relates to social functioning within the HIP group.

Several limitations should be considered. First, the predominantly cross-sectional nature of the analyses prevents causal or temporal conclusions about the associations between PLEs, adversity, distress, and social functioning. Second, all constructs were assessed using self-report measures, which may introduce reporting biases. Third, social functioning was operationalised through social anxiety, FNE, and perceived social rank. These factors capture important subjective social-cognitive and affective aspects of social functioning, but do not represent the entirety of this multidimensional construct. Replicating this study in larger samples and using broader measures of social functioning will further validate and strengthen the robustness of the findings. Future research may also clarify the directionality of the relationship between PLE-related distress and social rank appraisals.

Overall, the findings highlight HIP-related distress and perceived social rank as important factors in understanding social difficulties in adolescents experiencing HIP. Rather than HIP occurrence alone, distress associated with these experiences may be particularly relevant to how adolescents perceive their social position, while perception of one’s social position may also influence the degree to which PLEs are appraised as distressing. Furthermore, the findings stress the importance of dividing social functioning into its components to better understand mechanisms and identify potential targets for prevention and intervention. Further longitudinal research should examine the temporal relationships between PLEs, adversity, distress, and different components of social functioning. PLE-related distress and social-rank appraisals represent useful targets for early identification and preventive interventions in at-risk youth.

## Data Availability

The data that support the findings of this study are not publicly available due to their sensitive nature but are available from the corresponding authors upon reasonable request. The data are stored in a controlled-access repository at the Department of Clinical Psychology and Digital Psychotherapy, Bochum, Germany.

