## Supplementary materials for "Psychotic-Like Experiences and Social Functioning: The Impact of Adversity and Distress"

**Table S1.**

*Bivariate Pearson product–moment correlations among variables in the HIP group*

| Variables | *M* | *SD* | 1. | 2. | 3. | 4. | 5. | 6. |
| --- | --- | --- | --- | --- | --- | --- | --- | --- |
| 1.   HIP-related distress | .774 | .704 | 1.00 |  |  |  |  |  |
| 2. Adversity | 4.131 | 3.435 | .37***  [.170, .542] | 1.00 |  |  |  |  |
| 3. Perceived Social Rank | 43.845 | 17.014 | -0.38***  [-0.550, -0.181] | -0.15  [-0.349, .071] | 1.00 |  |  |  |
| 4. FNE | 41.429 | 14.920 | .15  [-0.069, .351] | .19  [-0.030, .385] | -0.44***  [-0.597, -0.248] | 1.00 |  |  |
| 5. Social Anxiety | 47.643 | 29.298 | .20  [-0.012, .400] | .15  [-0.069, .350] | -0.39***  [-0.555, -0.188] | .71***  [.590, .805] | 1.00 |  |
| 6. Number of HIP | 1.655 | .814 | .63***  [.484, .746] | .32**  [.111, .498] | -0.28**  [-0.469, -0.073] | .00  [-0.218, .211] | .11  [-0.110, .314] | 1.00 |

*Note: N* = 84. Values are Pearson’s *r*, with 95% confidence intervals in square brackets. *M* = mean; *SD* = standard deviation; HIP = highly indicative psychotic-like experience; FNE = fear of negative evaluation. *p* < .05, p < .01, *p* < .001.

**Table S2.**

*Parallel mediation analyses linking number of HIP to social-functioning indicators via adversity and HIP-related distress*

| Path | *b* | *SE* | 95% CI | *p* |
| --- | --- | --- | --- | --- |
| Number of HIP - adversity | 1.342 | .499 | [.321, 2.227] | .005 |
| Number of HIP - HIP-related distress | .548 | .082 | [.393, .711] | < .001 |
| Social Anxiety |  |  |  |  |
| Total effect: Number of HIP – social anxiety | 3.849 | 3.862 | [-3.925, 11.469] | .319 |
| Direct effect: Number of HIP – social anxiety | -1.740 | 5.433 | [-12.866, 8.576] | .749 |
| Adversity – social anxiety | .749 | .968 | [-.986, 2.854] | .439 |
| HIP-related distress – social anxiety | 8.372 | 6.810 | [-4.331, 21.652] | .219 |
| Indirect effect via adversity | 1.005 | 1.438 | [-1.061, 5.004] | .485 |
| Indirect effect via HIP-related distress | 4.584 | 3.997 | [-2.131, 13.207] | .249 |
| FNE |  |  |  |  |
| Total effect: Number of HIP - FNE | -.065 | 2.132 | [-4.261, 4.161] | .976 |
| Direct effect: Number of HIP - FNE | -3.400 | 2.690 | [-8.840, 1.799] | .206 |
| Adversity - FNE | .738 | .566 | [-.303, 1.903] | .192 |
| HIP-related distress - FNE | 4.282 | 3.412 | [-2.066, 11.268] | .210 |
| Indirect effect via adversity | .991 | 1.988 | [-.228, 3.442] | .277 |
| Indirect effect via HIP-related distress | 2.344 | 2.132 | [-4.261, 4.161] | .238 |
| Perceived social rank (SCS) |  |  |  |  |
| Total effect: Number of HIP - SCS | -5.919 | 2.150 | [-9.947, -1.557] | .006 |
| Direct effect: Number of HIP - SCS | -1.483 | 2.965 | [-6.982, 4.716] | .617 |
| Adversity - SCS | .010 | .531 | [-1.129, .964] | .986 |
| HIP-related distress - SCS | -8.125 | 3.333 | [-14.499, -1.280] | .015 |
| Indirect effect via adversity | .013 | .771 | [-1.826, 1.282] | .987 |
| Indirect effect via HIP-related distress | -4.449 | 1.989 | [-9.052, -.963] | .025 |

*Note. N* = 84. Unstandardised coefficients are reported. FNE = Brief Fear of Negative Evaluation Scale; SCS = Social Comparison Scale. Indirect effects were tested using 5,000 nonparametric bootstrap samples with bias-corrected 95% confidence intervals.
